# PI-MuPhi-Net: Physics-informed neural network based reconstruction of absorption and transient fluence rate in time-domain near-infrared optical tomography

**DOI:** 10.64898/2026.12.15.26370514

**Authors:** A. Serrano, D. Gaiki, S. Spinthaki, M. Ackermann, L. Lanini, D. Yacheur, A. Kalyanov, M. Wolf, J. Jiang

## Abstract

Time-domain near-infrared optical tomography (TD-NIROT), also known as time-domain diffuse optical tomography (TD-DOT), reconstructs tissue optical properties from photon arrival-time distributions measured at the tissue surface. Conventional reconstruction methods often repeatedly solve a light-propagation model and are therefore computationally demanding. Pure data-driven networks offer faster predictions, but fitting reference data alone does not explicitly enforce the physics of light propagation in tissue.

To ensure fast inference and physical consistency, we introduce PI-MuPhi-Net, a physics-informed neural network (PINN) that jointly reconstructs the absorption map and the transient fluence rate from the temporal signals recorded by the detectors. During training, the two fields are coupled through residuals of the time-dependent diffusion equation, discretized using the finite element method (FEM) and Crank-Nicolson time stepping, together with a source-initialization residual.

We compared PI-MuPhi-Net with MuPhi-Net, which has the same architecture and supervised losses but is trained without physics-informed penalties. Both models were evaluated using two-dimensional tissue simulations with a homogeneous background and one or two circular inclusions with higher absorption. PI-MuPhi-Net substantially reduced the physical residuals, lowered mean absorption errors and improved fluence-rate accuracy. Improvements in contrast recovery were particularly pronounced for large, closely spaced inclusions, with mean contrast error decreasing from 15.86% to 12.31% under clean conditions and from 45.50% to 38.72% under noisy conditions after noise-aware refinement.

In a separate continuation, we introduced additional training geometries containing one to four inclusions and used a U-Net to refine the absorption maps. PI-MuPhi-Net also achieved lower errors than MuPhi-Net on five-inclusion configurations, extending the observed improvement to an inclusion count beyond that used during training.

These results demonstrate that our PI-MuPhi-Net pipeline for TD-NIROT improves reconstruction across the evaluated tests, especially in robustness to noise and capability of generalization. It retains the speed advantage of data-driven models while incorporating underlying physics, which is crucial for clinical applications.

## 1 Introduction

Near-infrared optical tomography (NIROT) is a promising non-invasive imaging technique that reconstructs internal optical properties from light measured at the tissue surface. Its sensitivity to tissue oxygenation makes it of particular interest for neonatal brain monitoring [1, 2]. In time-domain NIROT (TD-NIROT), short light pulses illuminate the tissue and detectors record photon arrival-time distributions, providing information about light propagation at different depths [3].

Image reconstruction using the full temporal signal is computationally intensive, especially for high-density systems. To reduce the amount of data handled during inversion, approaches in time-resolved diffuse optical imaging have used selected Fourier components [1], Mellin–Laplace transformed data [4], and temporal moments [5]. The choice of temporal representation also affects reconstruction quality. A simulation study found that using the full temporal signal improved reconstruction quality compared with frequency-domain data and temporal moments under noiseless conditions, particularly for deeper inclusions. This advantage was no longer apparent at noise levels comparable to experimental measurements [6]. These findings motivate reconstruction methods that efficiently exploit temporal information while remaining robust to noise.

Recovering the spatial distribution of optical properties from surface measurements requires solving an inverse problem. Scattering and absorption in tissue make it difficult to achieve high spatial resolution and accurate quantification. The inverse problem is also generally ill-posed, with reconstructions that can be sensitive to measurement noise. An overview of these challenges and the model-based reconstruction workflow, including measurements, forward modelling, optimization and the resulting images, is provided in [7]. Strategies to address these difficulties fall into three categories, model-based, data-driven, and hybrid approaches that combine physical models and learning.

Model-based methods rely on a model of light propagation. Distributions of tissue optical properties are iteratively adjusted to reduce the discrepancy between simulated and measured signals, with regularization to stabilize the solution [1]. The diffusion equation, often solved using the finite element method (FEM), provides a practical model for highly scattering tissue [8]. These approaches have enabled dynamic three-dimensional imaging, studies of resolution and penetration depth, and imaging of deep haemorrhage- and ischaemia-mimicking inclusions in neonatal head phantoms [3, 9, 10]. However, repeated forward-model calculations are costly, especially for large time-resolved datasets [11].

Data-driven reconstruction learns relationships between optical measurements and tissue properties, avoiding repeated forward modeling. Deep learning (DL) implements this mapping through neural networks, enabling rapid reconstruction once trained [12]. A recent review summarizes advances in DL-based NIROT reconstruction, including quality, robustness and efficiency [13]. Examples include volumetric absorption reconstruction from continuous-wave measurements with FDU-Net [14] and its adaptation for joint absorption and reduced-scattering reconstruction from frequency-domain data [15]. Autoencoder-based methods have also learned mappings between compressed representations of measurements and absorption maps [16]. Other studies address absorption reconstruction from single-source measurements [17] and joint reconstruction and lesion localization from limited-angle acquisition [18]. For temporal data, recurrent networks have classified absorbing-inclusion locations directly from simulated time-domain signals [19]. These supervised approaches learn through agreement with reference outputs. However, this objective does not explicitly enforce consistency with the governing light-propagation equations, which is especially important in a problem where multiple solutions could be plausible.

One way to give physics an explicit role in reconstruction is to combine the light-propagation model with learned components. In these hybrid approaches, learning can guide the reconstruction process through updates based on Gauss–Newton search directions [20] or graph neural networks within FEM-based Levenberg–Marquardt iterations [21]. Learning can also help regularize the inverse problem, as in DOTnet 2.0, which incorporates learned regularization into model-based optimization [22]. In TD-NIROT, reconstruction algorithms have also been unfolded into trainable network layers, as in Unrolled-DOT using ISTA [23] and SENSOR-NET using a sensitivity-based algorithm [24]. SENSOR-NET additionally incorporates a sensitivity-equation data-fit loss computed from parameterized temporal measurements. In ultrasound-guided breast imaging, ML-PC also incorporates physical constraints into its loss function, combining Born-model consistency with ultrasound-derived anatomical information during fine-tuning [25].

Other hybrid approaches can also refine images obtained from model-based reconstruction. In volumetric NIROT, a hybrid convolutional network refines initial absorption images, with subsequent work evaluating its generalization to experimental phantom configurations beyond the training conditions [2, 26]. APU-Net follows a similar strategy and adds supervision based on optical measurement perturbations [27]. Physics can also guide network design, as in a volumetric absorption reconstruction network motivated by the Lippmann–Schwinger equation and convolutional framelets [28].

Several of these hybrid methods still require model-based calculations for each new case, either to generate an initial image or to compute iterative updates. A complementary strategy is to incorporate the governing differential equations directly into the training objective. Physics-informed neural networks (PINNs) achieve this by penalizing the residuals of these equations in the loss function, allowing data and physics to guide learning together [29]. When combined with a network that maps measurements directly to reconstructed fields, this approach can encourage physical consistency without requiring an iterative inverse solver at inference.

PINNs have been used to recover permittivity distributions in nano-optics [30] and to jointly estimate absorption and radiative intensity in inverse radiative transfer [31]. In time-domain fluorescence tomography, residual-based networks have been used to recover dynamic fluorophore distributions and emission fields through an inverse-source formulation [32]. Related work in quantitative photoacoustic tomography includes PIT-Net, which predicts absorption and an initial optical-fluence estimate, then refines fluence through a differentiable steady-state diffusion solver [33].

In TD-NIROT, the time-dependent diffusion equation provides a direct physical link between tissue absorption and the spatiotemporal evolution of fluence rate. Jointly predicting these quantities makes it possible to evaluate the residual of this equation within the tissue, even at locations where no measurements are available. This raises the question of whether enforcing physical consistency between the two predicted fields during training can improve absorption reconstruction from time-resolved surface measurements.

To address this question, we developed PI-MuPhi-Net, a physics-informed neural network that jointly reconstructs tissue absorption and transient fluence rate directly from time-domain NIROT measurements. During training, we coupled the two predictions by penalizing the residuals of the FEM-discretized time-dependent diffusion equation. Once trained, the network reconstructs both fields without requiring an iterative inverse solver. We evaluated the contribution of the physics-informed losses by comparing PI-MuPhi-Net with MuPhi-Net, which shares the same architecture and supervised losses but is trained without physical constraints. The two-dimensional simulation study included noise-aware refinement and reconstruction of configurations with an inclusion count beyond that used in training. To the best of our knowledge, this approach to jointly reconstructing absorption and transient fluence rate through the time-dependent diffusion equation has not previously been demonstrated in TD-NIROT.

## 2 Methods

### 2.1 Forward model and simulated measurements

#### 2.1.1 Light propagation model and finite-element solution

Light propagation in tissue can be described by the time-dependent diffusion equation [34, 35],

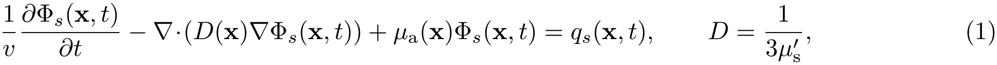

where Φ_*s*_(**x**, *t*) is the fluence rate at position **x** and time *t, µ*_a_ is the absorption coefficient, 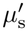 is the reduced scattering coefficient, *v* is the speed of light in the medium and *q*_*s*_ is the source term. At the tissue boundary, we imposed *D*∇ Φ_*s*_ · **n** + *β*Φ_*s*_ = 0, where **n** is the outward unit normal and *β* is the Robin boundary coefficient.

Spatial discretization with linear triangular finite elements gives

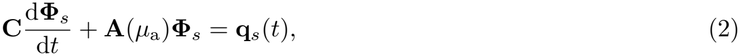

where **Φ**_*s*_ contains the nodal fluence rates, **C** is the mass matrix including 1*/v*, **A** contains diffusion, absorption and Robin boundary contributions, and **q**_*s*_(*t*) is the nodal source vector. The FEM forward problem was solved using Crank-Nicolson time integration with a fixed solver time step of *δt* = 2.5 ps.

#### 2.1.2 Simulation setup and dataset

The imaging geometry and simulated temporal signals are shown in Fig. 1. Simulations were generated with NIRFASTerFF (version 1.3.0) [8] on a circular tissue domain of radius 30 mm, and ten sources and ten detectors evenly distributed around the boundary. The mesh comprised 36,613 nodes and 72,384 triangular elements. Background absorption was *µ*_bg_ = 0.0075 mm^−1^, reduced scattering was 1 mm^−1^, and internal and external refractive indices were 1.4 and 1.0. The original dataset contained 2,500 tissue models, each with one or two circular inclusions of radii of 2.5-4.5 mm and *µ*_*a*_ of 0.02–0.10 mm^−1^. The dataset was split into 2,000 cases for training, 250 validation, and 250 test cases.

**Figure 1:**
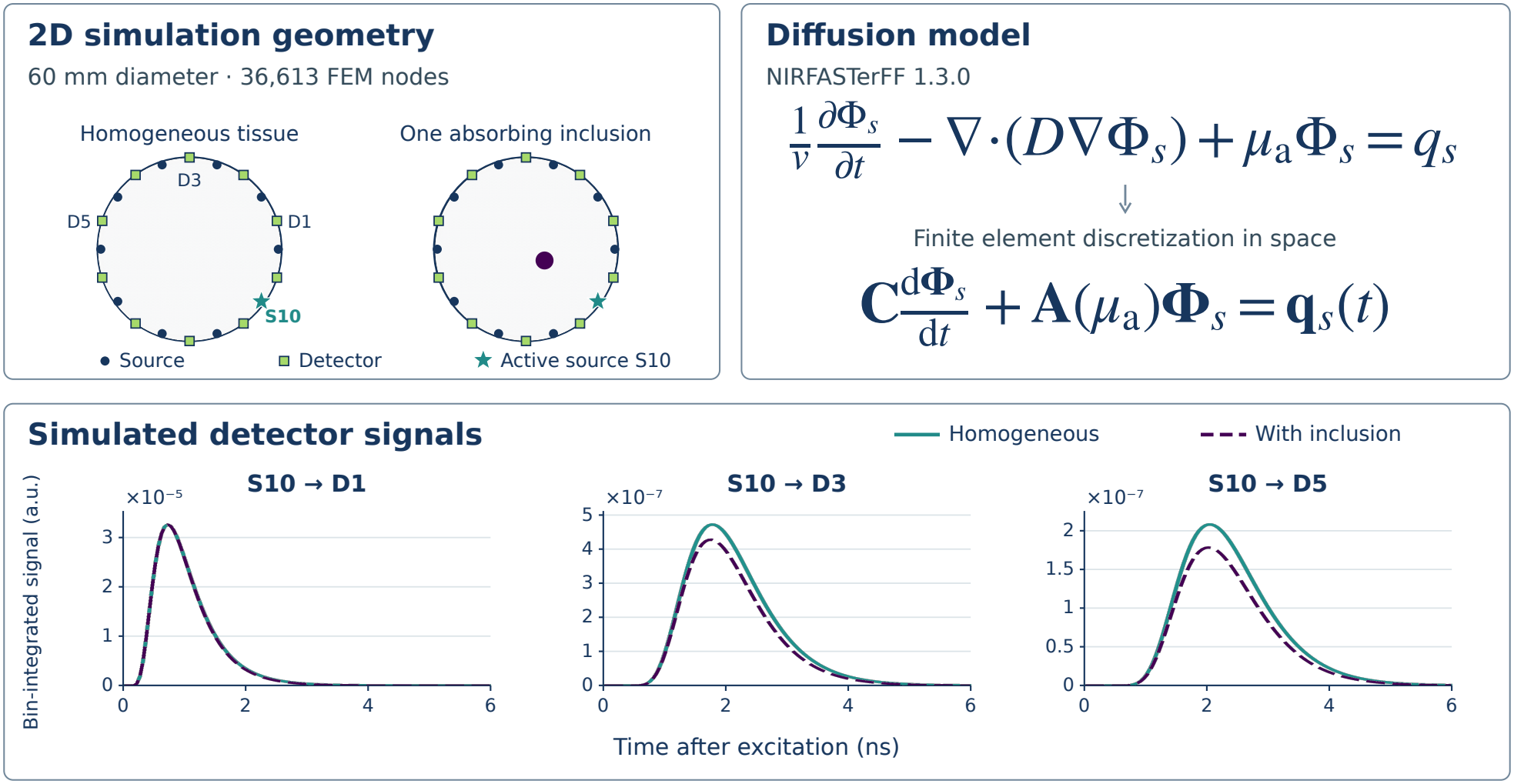
Simulation pipeline of forward model in TD NIROT. The upper left panel shows the source and detector positions for two tissue geometries, one homogeneous and one containing a single absorbing inclusion. The upper right panel shows the time-dependent diffusion equation and its spatial discretization using the finite element method. The lower panel compares the resulting detector signals for the two tissues after excitation at source S10. Each curve shows the signal integrated over successive 50 ps bins, with separate vertical scales for detectors D1, D3 and D5.

#### 2.1.3 Generation of time-resolved signals

For each tissue and source, the forward simulation provided the evolution of the nodal fluence rate following an impulsive excitation. The response over the first 6 ns was used to construct the simulated detector measurements inputted to the reconstruction network. This interval was divided into 120 temporal bins of width Δ*T* = 50 ps due to the real system temporal resolution. For a bin beginning at *τ*_*b*_, the mean fluence rate at mesh node *j* is

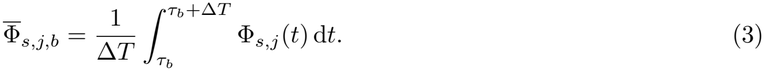

This average was computed by trapezoidal integration of the 21 FEM states spanning each bin, followed by division by Δ*T* . The simulated detector signal was obtained by interpolating this mean fluence rate to the detector position and multiplying by the bin duration:

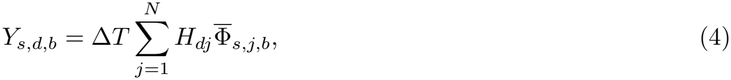

where *N* is the number of mesh nodes and *H*_*dj*_ is the interpolation weight of node *j* at detector *d*. Thus, *Y*_*s,d,b*_ represents the signal integrated at detector *d* during bin *b* following excitation by source *s*.

For each tissue, the ten sources, ten detectors, and 120 temporal bins formed a 10 *×* 10 *×* 120 measurement tensor. After preprocessing, this tensor was given to the shared encoder as the network input. The bin-averaged nodal fluence rates were retained as ground-truth targets for fluence reconstruction.

### 2.2 Physics-informed reconstruction of absorption and fluence rate

MuPhi-Net jointly reconstructs the tissue absorption and the transient fluence rate from time-domain measurements. Its physics-informed variant, PI-MuPhi-Net, uses the same architecture and augments the supervised training objective with physics-informed losses.

#### 2.2.1 Input preprocessing and network architecture

The measurement tensor is first divided by fixed source-detector scaling factors *α*_*sd*_, each defined as 10^−3^ times the median peak absolute signal amplitude across the training tissues. The scaled measurements are transformed using the inverse hyperbolic sine function and centered by subtracting the entrywise mean of the transformed training measurements. These preprocessing parameters remain unchanged for validation and testing. Within each model, the two reconstruction branches shown in Fig. 2 share an encoder with three Conv1D layers, which maps the preprocessed input to a 128-dimensional representation **h**. This representation is passed to two coordinate-based multilayer perceptrons (MLPs) for absorption and fluence-rate prediction.

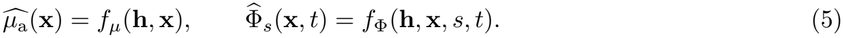

**Figure 2:**
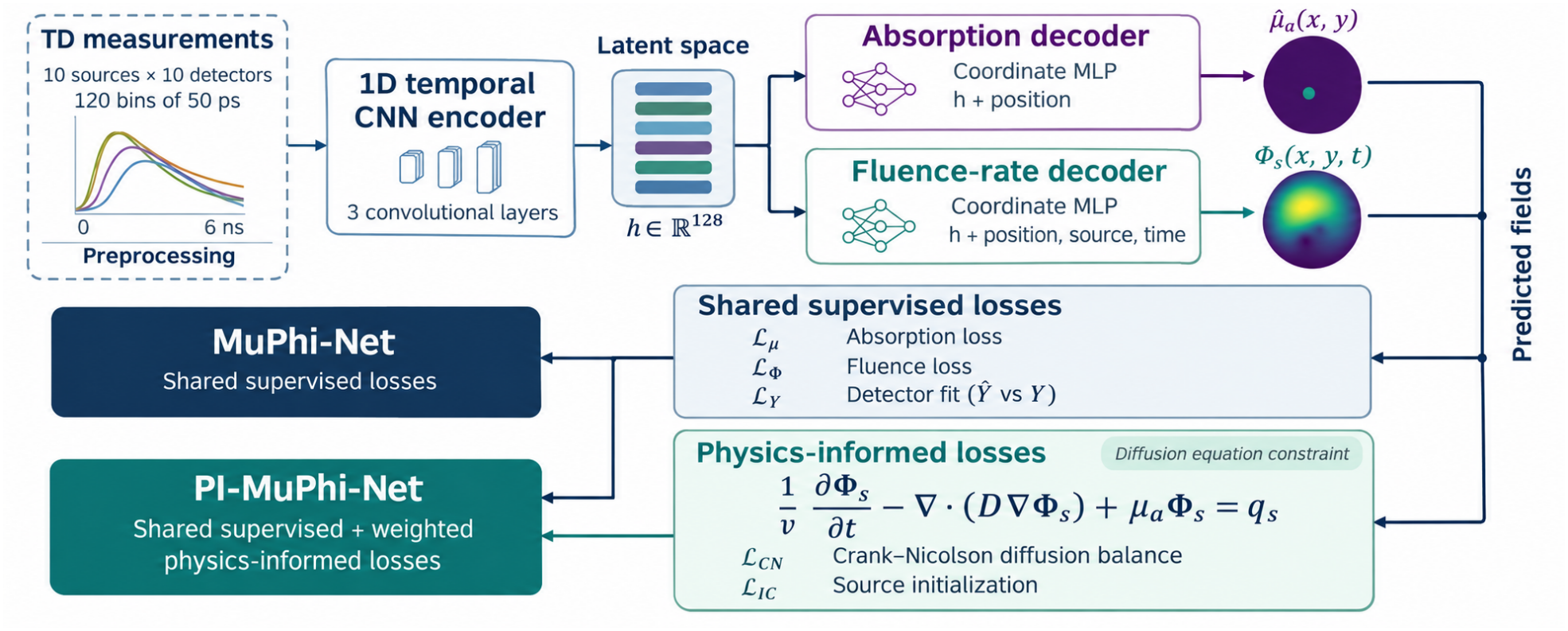
Shared reconstruction architecture and training objectives of MuPhi-Net and PI-MuPhi-Net for TD-NIROT. The encoder maps the detector signals to a shared latent representation. One decoder predicts the tissue absorption map, and the other predicts the transient fluence rate for a given source. Both models are trained on the three supervised targets. PI-MuPhi-Net also penalizes the residuals of the discrete diffusion equation and the source-initialization condition.

The absorption decoder estimates a coefficient at position **x** = (*x, y*), whereas the fluence decoder also depends on the source *s* and time *t*. Both have three hidden layers, with widths of 512 and 128, respectively. Bin means and detector integrals are then obtained using Eqs. 3 and 4.

#### 2.2.2 Supervised reconstruction objective

MuPhi-Net and PI-MuPhi-Net shared the same supervised loss, combining errors in the predicted absorption, transient fluence rate and detector signals:

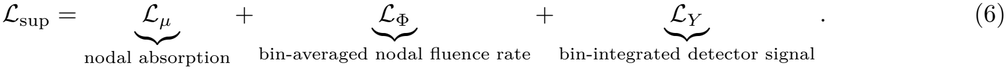

MuPhi-Net was trained by minimizing this supervised loss alone. For each tissue, we defined the three loss components as

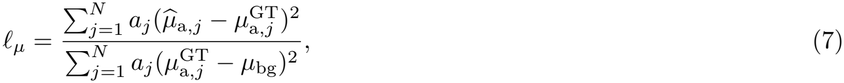

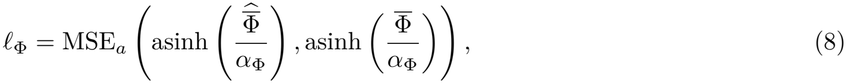

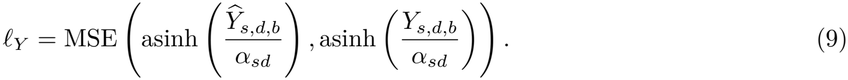

Here, *a*_*j*_ is the nodal area, calculated as one third of the sum of the areas of all triangles sharing node *j*. MSE_*a*_ denotes the area-weighted mean squared error over eligible mesh nodes, averaged across sources and time bins. We set *α*_Φ_ to 10^−3^ times the 90th percentile of bin-averaged fluence rates sampled from the training set. For detector signals, we used the same source-detector scaling factors *α*_*sd*_ as in the input preprocessing. Each loss component was averaged across tissues in the batch.

To reduce computational cost, we estimated the supervised losses using random sampling at each training update. For absorption, we sampled 2,048 mesh nodes per tissue across inclusion interiors, interfaces and background. We weighted the mean squared error in each region according to its area and computed the normalization term over the full mesh. For fluence rate, we used stratified spatiotemporal sampling to select 4,096 combinations of source, mesh node and time bin per tissue. We weighted the sampled errors according to the area of each spatial region and the number of bins in each temporal interval. For detector signals, we randomly selected two sources and 16 time bins, retaining all ten detectors.

#### 2.2.3 Physics-informed reconstruction objective

PI-MuPhi-Net couples the predicted absorption and transient fluence rate through the time-dependent diffusion equation. We used the predicted absorption map to define the FEM operator 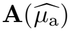 in Eq. (2) and penalized the Crank-Nicolson residual computed from the predicted fluence rates.

Let 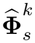 denote the predicted fluence rate at all mesh nodes at time step *k* for source *s*. After the source pulse, the Crank-Nicolson equation relates two consecutive time steps through the terms

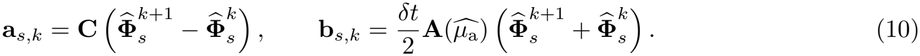

The first term describes the change in fluence rate over one time step. The second accounts for diffusion, absorption and light leaving the tissue at the boundary. The diffusion equation requires these two terms to sum to zero.

We applied two physical losses. The diffusion loss ℒ_CN_ measures how far this sum is from zero. The initialization loss ℒ_IC_ checks whether the first predicted fluence-rate field, 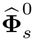, is consistent with the source pulse represented by the FEM vector **Q**_*s*_. We defined the normalized losses as

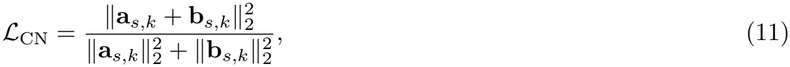

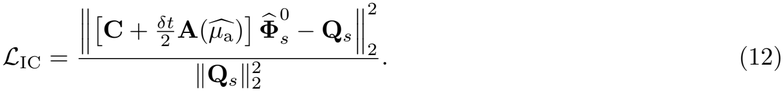

Both losses were evaluated over all mesh nodes, and their gradients updated the shared encoder and both decoders. The total training loss for PI-MuPhi-Net is the sum of the supervised loss and the two weighted physics-informed penalties.

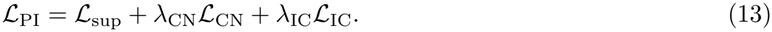

#### 2.2.4 Training and optimization

MuPhi-Net and PI-MuPhi-Net were initialized with identical weights and trained separately for 700 epochs with the same batch and query schedules. AdamW used a batch size of eight and 250 updates per epoch, with initial learning rates of 10^−4^ for the encoder and absorption decoder and 10^−3^ for the fluence decoder, decaying to one tenth through a cosine schedule. All three components remained trainable. In PI-MuPhi-Net, the effective weights *λ*_CN_ and *λ*_IC_ were adjusted by balancing gradient norms on the fluence decoder.

### 2.3 Noise robustness and generalization to higher inclusion counts

We conducted two independent experiments (Fig. 3). In each experiment, MuPhi-Net and PI-MuPhi-Net started from their respective epoch-700 checkpoints and received the same training budget. The first examined reconstruction from noisy detector signals. The second tested whether the models could reconstruct tissues with more inclusions than they had seen during training.

**Figure 3:**
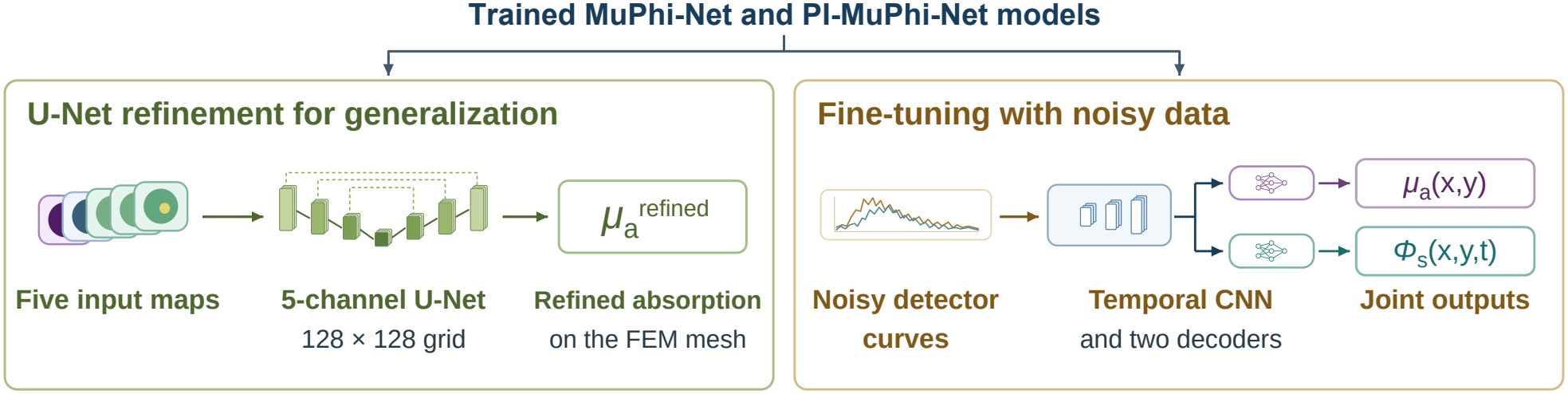
Two independent continuations of MuPhi-Net and PI-MuPhi-Net. On the left, a U-Net refines the initial absorption map for reconstruction at higher inclusion counts. On the right, the encoder and both decoders are fine-tuned with noisy detector signals.

#### Noise-aware refinement

Before preprocessing, we added Gaussian noise with parameters derived from measurements reported for the TD-NIROT system we plan to use in future experiments [6]. To transfer their noise level to our simulated signals, we expressed the measured noise mean (0.59 counts) and standard deviation (4.87 counts) relative to the reference signal (2795.08 counts). The noisy signal in bin *b* was

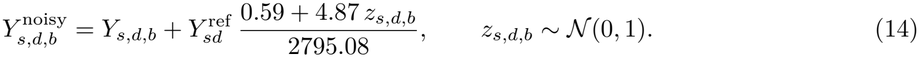

For each source–detector pair, we averaged the clean curves from 200 training tissues, 100 with one inclusion and 100 with two. On this mean curve, we averaged the consecutive bins around the peak whose signal was at least half the peak value. This gave one reference amplitude 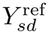 for all tissues and bins of that pair.

We fine-tuned the encoder and both decoders on 200 training tissues for 100 epochs (25 updates per epoch). Each batch contained four clean and four noisy inputs. Both models used clean targets and the same noise realizations.

#### Generalization to higher inclusion counts

We added 692 tissues with up to four inclusions to the training pool and tested both models on compact groups of five inclusions. A U-Net refined the initial absorption estimate using five maps on a 128 *×* 128 grid. Its inputs were the log absorption ratio 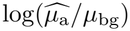, the tissue mask and three maps estimating where absorption differed from a homogeneous background. We obtained these three maps by comparing temporal summaries of the tissue and background detector signals, then mapping the differences onto the grid using a fixed FEM sensitivity matrix at three regularization levels.

We interpolated the U-Net’s correction Δ onto the FEM mesh to obtain 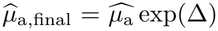. In both models, the encoder remained frozen for all 60 additional epochs while we fine-tuned both decoders and trained the newly added U-Net. PI-MuPhi-Net used the corrected absorption map to compute its physical losses.

### 2.4 Evaluation design and metrics

#### 2.4.1 Evaluation datasets and experimental conditions

We evaluated MuPhi-Net and PI-MuPhi-Net in four experiments. The first two used clean measurements, the third added noise, and the fourth tested generalization to unseen tissue with more inclusions than those in the training.

##### Clean test set

We first evaluated MuPhi-Net and PI-MuPhi-Net on the original test set of 250 simulated tissues with one or two inclusions. Using clean detector signals, we assessed the accuracy of the reconstructed absorption and transient fluence rate, as well as their agreement with the physical model.

We were particularly interested in whether coupling absorption and fluence rate during training could help recover inclusion contrast under two challenging conditions: when inclusions were close together and when detector signals were noisy.

Physical consistency was additionally assessed on a fixed subset of test tissues containing one or two inclusions, using normalized squared residuals of the discrete diffusion equation and source initialization.

##### Inclusion spacing

To study inclusion spacing, we used a separate set of 300 configurations with clean measurements. We simulated 100 matched families of two-inclusion geometries, each at three edge-to-edge gap ranges (1–3, 3–5 and 5–7 mm). Within these 300 configurations, our target group was this one where the gap was the smallest (1–3 mm).

##### Noisy measurements

To study noise, we used the original 250 tissues under the described noise. After noise-aware refinement, both our models were evaluated. We also examined tissues with closely spaced inclusions under noisy conditions.

##### Generalization to higher inclusion counts

Finally, after the separate U-Net refinement, we evaluated both models on compact configurations containing five inclusions. The training data for this experiment contained at most four inclusions per tissue.

#### 2.4.2 Reconstruction accuracy metrics

Absorption reconstruction was our main focus and was evaluated using three metrics. Within the central region of interest (ROI) of radius 20 mm, we normalized the area-weighted *L*_2_ norm of the absorption error by the corresponding norm of the true absorption contrast relative to background. Inclusion RMSE was the area-weighted root mean squared error over nodes inside the true inclusions, expressed in mm^−1^. For each inclusion, we defined contrast as its area-weighted mean absorption minus the background absorption. We averaged the absolute percentage error in contrast over the inclusions in each tissue. All three metrics were then averaged across tissues. We also evaluated transient fluence-rate accuracy using the relative *L*_2_ error between predicted and FEM-reference bin-averaged fields, pooled over the evaluated spatial points, sources, temporal bins and test tissues.

## 3 Results

### Clean test set

The 250 test tissues comprised 125 with one circular inclusion and 125 with two. Across the full set, PI-MuPhi-Net modestly reduced all three mean absorption errors relative to MuPhi-Net. The relative *L*_2_ error in the region of interest (ROI) fell from 0.2724 to 0.2672, inclusion RMSE from 0.01121 to 0.01075 mm^−1^, and contrast error from 9.42% to 9.01%. The largest relative improvement was in transient fluence rate, whose relative *L*_2_ error fell by 33.9%, from 0.07950 to 0.05257. On the subset used to assess physical consistency, PI-MuPhi-Net reduced the pooled normalized squared diffusion residual from 0.5131 to 0.01165 relative to MuPhi-Net. The normalized squared source-initialization residual decreased from 0.9991 to 0.000117.

### Inclusion spacing

Across the 300 configurations in the separate spacing experiment, PI-MuPhi-Net reduced mean ROI error from 0.3819 to 0.3732 and mean contrast error from 15.14% to 13.27%. The reduction in contrast error was larger for the 32 tissues with two large, closely spaced inclusions, with both radii greater than 3.5 mm and an edge-to-edge gap of 1–3 mm (Table 1). Figure 4A illustrates how the two models recovered absorption in neighboring inclusions.

**Table 1.** Mean absorption errors for closely spaced pairs in the clean and noisy tests and compact groups of five inclusions.

|  |  | ROI *L*<sub>2</sub> |  | Inclusion RMSE (mm<sup>−1</sup>) |  | Contrast error (%) |  |
| Configuration | *n* | MuPhi-Net | PI-MuPhi-Net | MuPhi-Net | PI-MuPhi-Net | MuPhi-Net | PI-MuPhi-Net |
|---|---|---|---|---|---|---|---|
| Close pair (clean) | 32 | 0.3999 | 0.3758 | 0.01795 | 0.01703 | 15.86 | 12.31 |
| Close pair (noisy) | 15 | 0.7650 | 0.7163 | 0.03630 | 0.03272 | 45.50 | 38.72 |
| Compact group of five | 22 | 0.7554 | 0.7161 | 0.02351 | 0.02157 | 39.23 | 36.36 |

**Figure 4:**
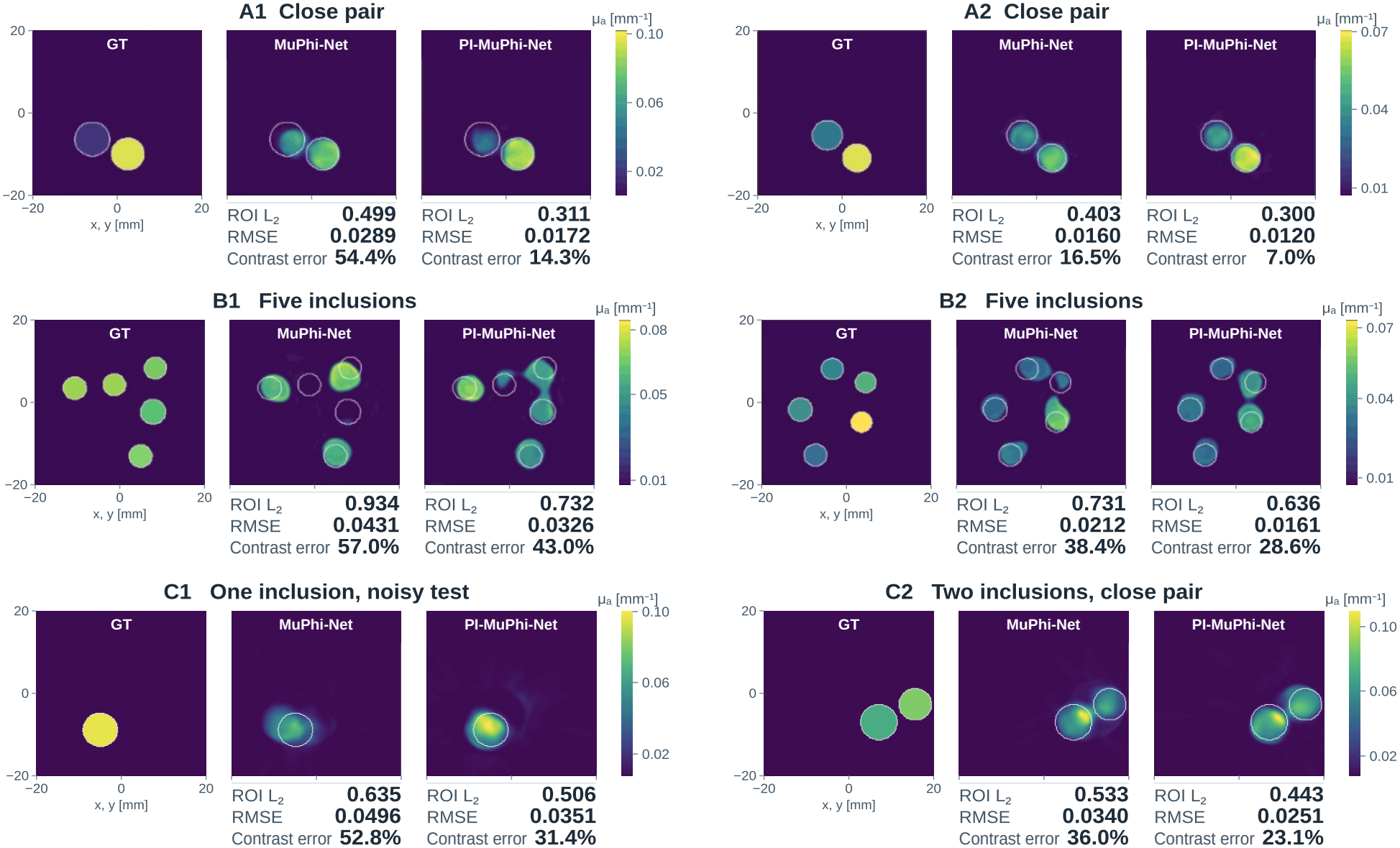
Selected absorption reconstructions. (A) Closely spaced inclusions with clean measurements. (B) Compact five-inclusion configurations after U-Net refinement. (C) A single inclusion and a close pair after noise-aware refinement. Ground truth (GT), MuPhi-Net and PI-MuPhi-Net share a color scale within each example. White contours mark the true inclusion boundaries. RMSE is evaluated within the true inclusions and is expressed in mm^−1^.

### Noisy measurements

After noise-aware refinement, we evaluated both models on noisy signals from the original 250 tissues. PI-MuPhi-Net reduced mean ROI error from 0.7182 to 0.7043 and mean contrast error from 49.43% to 47.06%. As in the clean spacing experiment, the contrast improvement was more pronounced in the cases with closely spaced inclusions (Table 1). Figure 4C shows noisy reconstructions for a single inclusion and a close pair.

### Compact groups of five inclusions

After the separate U-Net refinement, PI-MuPhi-Net achieved lower mean errors than MuPhi-Net on all three absorption metrics across five-inclusion configurations (Table 1). Figure 4B illustrates these differences in two examples, with more complete recovery of the inclusion pattern in the first and lower inclusion RMSE and contrast error in both. This extended the observed improvement to groups containing one more inclusion than either model had seen during training.

## 4 Discussion

We developed a reconstruction pipeline that works directly with time-domain NIROT measurements and uses spatiotemporal sampling to reduce the number of field evaluations required at each training update. A shared encoder maps the measurements into a common latent representation, from which two separate decoders predict absorption and transient fluence rate. These predictions are coupled during training through residuals of the diffusion equation, allowing the physical relationship between both quantities to guide their reconstruction.

Our results suggest that linking the predictions of absorption and transient fluence rate through the diffusion equation is particularly useful when inclusions are difficult to reconstruct, including under noisy conditions or in previously unseen configurations. Addressing these challenges is important for the future clinical application of the model.

We will next test whether these gains extend to volumetric TD-NIROT using tissue-mimicking phantoms. We are particularly interested in whether the diffusion constraint improves contrast recovery for deeper inclusions or when detector signals are weak or noisy. We will also assess how well the 3D model generalizes to inclusion configurations and noise conditions beyond those used for training.

## 5 Conclusion

We developed PI-MuPhi-Net, a PINN-based reconstruction pipeline for TD-NIROT. Compared with MuPhi-Net, which uses the same architecture without physics-informed losses, PI-MuPhi-Net improved absorption reconstruction across the evaluated tests, including noisy measurements and previously unseen inclusion configurations. Physics-informed training also improved fluence reconstruction and physical consistency, with lower diffusion and initial-condition residuals. The trained network reconstructs directly, without a model-based inverse solver, while retaining the physical constraints during training. This makes fast-learning reconstruction more robust and physically consistent, which is a step toward real-time, reliable medical imaging.

## Data Availability

The simulated datasets and numerical results underlying this study are available from the corresponding authors upon reasonable request.

